# Spatiotemporal modeling of excess deaths attributable to underreporting adjusted SARS-CoV-2 infection among USA state-level older populations

**DOI:** 10.64898/2026.12.21.26371175

**Authors:** Jingxin Lei, Julie A. Bettinger, Michael A Irvine, Ying C MacNab

**Affiliations:** School of Population and Public Health, Faculty of Medicine, University of British Columbia, Vancouver, British Columbia, Canada; Division of Infectious Diseases, Department of Pediatrics, Faculty of Medicine, University of British Columbia; Vaccine Evaluation Center, BC Children’s Hospital Research Institute, Vancouver, British Columbia, Canada; British Columbia Centre for Disease Control, Vancouver, British Columbia, Canada; Faculty of Health Sciences, Simon Fraser University, Burnaby, British Columbia, Canada; Department of Statistics, University of British Columbia, Vancouver, British Columbia, Canada

**Keywords:** Excess mortality, COVID-19, Bayesian spatiotemporal model, underreporting

## Abstract

Estimating mortality burden of disease using population-level data is a challenging yet essential task in epidemiology, especially in a crisis situation when information is imperfect. Recent literature on modeling disease-attributable excess mortality address gaps in quantifying infection-associated deaths. We present an innovative application of a Bayesian regression model framework for spatiotemporal areal-data, from which time-varying effects of infection rates and death rates not coded to COVID-19 were estimated through a data-driven weight and a dynamic conditional autoregressive spatiotemporal random effects structure with time-varying scale parameters. Accounting for potential influences of areal-level demographic, socioeconomic, and health characteristics, the developed model enabled predictions of monthly state- and national-level excess COVID-19 deaths attributable to underreporting-adjusted SARS-CoV-2 infection among population aged 65+ in the USA from June 2020 to February 2022, unveiling spatial and temporal patterns and variations in excess death rates. An estimated 44,350 (95% Credible Interval: 25,754 – 63,142) excess deaths were attributable to SARS-CoV-2 infection, representing 6.6% (4.0%–9.2%) of the estimated total COVID-19 deaths (reported plus excess). The study adds new insights into the importance of in-depth sensitivity analyses with careful considerations and assessment of the data likelihood and random effects prior specifications and parameterisations under the proposed Bayesian model framework.

## Introduction

Estimating the mortality burden associated with emerging diseases remains a significant challenge in epidemiology. Direct measurements like cause of death codes recorded in Vital Statistics can suffer from misdiagnosis and delayed reporting, especially when a disease has newly emerged^1^ or acts as a contributing factor^2,3^ rather than the sole underlying cause of death.

Various statistical approaches have been developed to address this surveillance gap. One of the most widely used metrics is all-cause excess mortality, defined as the difference between the observed number of deaths and the expected (baseline) deaths derived from historical mortality trends^4–7^. One major limitation of the classic excess mortality methods is lack of specificity: it estimates the total number of deaths without distinguishing underlying mechanisms. For example, excess mortality during the COVID-19 pandemic can be a composite outcome of direct SARS-CoV-2 infections and overloaded health facilities^8^, restricted access to healthcare resources^9–11^, and undertreatment of pre-existing chronic conditions^12,13^. Thus, attributing all excess mortality to SARS-CoV-2 infections is inaccurate. In addition, classic excess mortality methods are more interpretable when the exposure of concern is a short time-limited crisis event such as natural disasters, heatwaves, or seasonal epidemics^14^. With longer time-horizons, the exposure becomes less well-defined and the attribution becomes harder to articulate^7^. Prolonged crises can also disrupt the surveillance systems through changes in testing, reporting practices, and healthcare access, so that observed trends may reflect shifts in data collection as well as changes in the health burden. Therefore, estimators of disease-attributable mortality are required to isolate unrecognized deaths specifically associated with disease infection, providing a critical missing piece of the picture.

In response, researchers have developed data-driven and semi-mechanistic methods that link mortality to other disease indicators including infection, vaccination coverage, and hospitalizations. These approaches estimate mortality as the product of total infections and the infection fatality ratio (IFR), with infections derived from reporting systems^15,16^ or seroprevalence studies^17–19^ and IFR estimated via clinical trials or longitudinal studies^20–22^. Alternatively, surveillance-based methods^23^ estimate burden by scaling up lab-confirmed hospitalizations and deaths, with statistical adjustments for under-detection, test sensitivity, and population representativeness.

Regression-based methods have also been developed and refined to estimate influenza-related mortality and other viral respiratory infections^24–28^. This framework typically assumes linear, Poisson, or negative binomial distributions of the observed deaths (i.e., the data likelihood) and regress them against proxies of viral circulation, such as test positivity rates and incidence data. The portion of mortality captured by the coefficients associated with these viral proxies is then defined as the disease-attributable mortality. Due to its capacity to model multiple co-circulating pathogens simultaneously, its intuitive interpretation, and its relative ease of implementation, this framework has been adopted extensively for routine public health surveillance^29^. However, a purely statistical estimation of this relationship can result in under-attribution, where the model fails to capture deaths already clinically confirmed as disease due to statistical correlation being weakened by data noise or reporting lags^1,30^.

Iuliano et al.^1^ proposed a Bayesian generalized linear mixed effects model (GLMM) framework with spatial random intercepts for spatiotemporal areal data, in order to quantify *excess* deaths attributable to SARS-CoV-2 infection by modeling all-cause deaths minus COVID-19 deaths (referred as “deaths not coded to COVID-19” hereafter) against SARS-CoV-2 test positivity (as a proxy for virus activity) while avoiding under-attribution and potential double-counting. Under the Iuliano et al. model framework, excess deaths attributable to SARS-CoV-2 infection was defined as the difference of predicted deaths between the reality with SARS-CoV-2 circulation and the counterfactual circumstance with no SARS-CoV-2 circulation. Zhang et al.^30,31^ advanced this framework in two respects that are relevant to the present study. Zhang et al.^30^ extended the Iuliano et al. model by introducing spatiotemporal random effects, comparing an additive spatial and temporal random effects prior specification against a dynamic spatial prior specification, both with time-invariant scale parameters; the additive model was shown to outperform the dynamic model in terms of the widely available information criterion (WAIC). In a subsequent work, Zhang et al.^31^ allowed time-varying regression coefficients in the model and showed through a simulation study that the model with the additive random effects prior specification recovers both the time-varying regression coefficients and excess deaths with reasonable posterior coverage rates.

The authors of these studies identified several open problems, which motivated the present work. First, as Iuliano et al.^1^ noted, test positivity can be heavily sensitive to testing policy. Test positivity was biased upward early in the pandemic when laboratory testing was restricted to individuals with clinical symptoms and specific travel histories. Later, as testing became widely available including routine screening of asymptomatic individuals, test positivity trended downward due to increased tests on non-infected individuals and repeated tests on single individuals over a short period. Second, Zhang et al.^31^ noted that no covariates except age were considered in their analyses. Incorporating additional population features beyond age structure, such as socioeconomic status and clinical characteristics, can reduce residual confounding and improve estimation accuracy. Third, Zhang et al.^31^ noted that their additive residual process could be replaced by a more flexible non-additive alternative. Fourth, they reported that time-varying coefficients for the highly correlated lag-1 and lag-2 week test positivity can be weakly identified at smaller sample sizes.

To address the problems identified above, in this study, we develop Bayesian spatiotemporal models under Zhang et al^31^ model framework to estimate state-month excess COVID-19 deaths among people aged 65 and above during June 2020 - February 2022 in the United States. Older adults have experienced substantially higher COVID-19 mortality compared with younger age groups^1,31^ and are therefore the focus of the study. First, to reduce the influence of changes in testing policy, we replace test positivity with underreporting-adjusted SARS-CoV-2 infection incidence as the proxy for viral circulation, estimated from a previously established reporting-rate model^32^, and compare it against reported lab-confirmed incidence. Second, to address residual confounding, we adjust for state-level demographic, socioeconomic, and health characteristics and examine effect modification, allowing a more nuanced disentanglement of factors associated with deaths not coded to COVID-19. Third, we extend the Zhang et al.^30^ dynamic residual (random effects) process by allowing its scale parameters to vary by month, and we re-examine the comparison between the models with additive and dynamic random effects structures. Fourth, to address the covariate collinearity, we estimate the contribution of monthly infection incidence through a data-driven tuning parameter applied via a forward shift operator^28^, an alternative to estimating separate time-varying coefficients for each lag. Throughout the analyses, we rely on publicly accessible monthly data, demonstrating the feasibility of this approach where restricted-access surveillance data are unavailable.

## Methods

### Data

We obtained publicly available population-level data from April 2020 – February 2022 (see Supplementary Table S1 for details). The study population was adults aged 65 years and older in the 48 contiguous states of United States and the District of Columbia, given the elevated COVID-19 mortality among the older population and the public availability of mortality data for this age group. We then aggregated county-level data by state and daily data by month. Analyses were conducted using R^33^ and Stan^34^.

#### Outcome

The main outcome is the state-month excess deaths attributable to SARS-CoV-2 infection (i.e., excess COVID-19 deaths), defined as the difference of estimated state-month deaths not coded to COVID-19 between the reality with SARS-CoV-2 circulation and the counterfactual circumstance with no SARS-CoV-2 circulation. Deaths not coded to COVID-19 are all-cause deaths minus reported COVID-19 deaths, where all-cause deaths are the total deaths reported to National Center for Health Statistics and COVID-19 deaths were reported through national death certificates either using the ICD-10 assigned code (U07.1) or through free text on the form as either the underlying cause coded or a contributing cause of death^35^.

#### Exposure of interest

The exposure of interest is the underreporting-adjusted monthly SARS-CoV-2 infection incidence, estimated using a previously established model^32^. Briefly, in Lei et al.^32^, it was assumed that the reported SARS-CoV-2 infection was a fraction of the true monthly SARS-CoV-2 infection, where the reporting rate was modeled against time-varying testing policies and an elicited informative prior is placed on the base-line reporting rate. The true number of monthly SARS-CoV-2 infections was modeled as a function of a state’s population size and demographics. Reported SARS-CoV-2 infections were measured based on CDC definition of COVID-19 surveillance cases with confirmatory laboratory evidence^36^. In the present study, posterior median estimates of the true SARS-CoV-2 infection incidence were used as the exposure of interest. In the main model (to be presented shortly), we included monthly infection incidences in the same month and the preceding month since the average time from SARS-CoV-2 infection to death was estimated to be approximately three to four weeks^20,37^.

#### Covariates and effect modifiers

We adjusted for state-level socio-economic and health indicators to control for potential confounding effects suggested in the literature^32,38,39^, namely the population density (at log scale), social vulnerability index (four themes: socioeconomic status, household characteristics, racial & ethnic minority status, and housing type & transportation and aggregated from county to state level)^40^, estimated point prevalence of multiple chronic conditions among 65 years and above (referred as MCC prevalence hereafter)^41,42^, total cardiovascular disease hospitalization rate, and age distribution among 65 years and above (% 65-74, % 75-84, and % 85+). Rates and proportions were entered in the model on the 0–1 scale, and all covariates were centered at their national means. We also examined the potential effect modification of age distribution and MCC prevalence on the association between SARS-CoV-2 infection and deaths not coded to COVID-19.

### Statistical model

In this section, we introduce the following generalized linear mixed effects spatiotemporal regression model (also named the main model hereafter) for the estimation and inference of monthly and state-level COVID-19 attributable deaths, using underreporting adjusted SARS-CoV-2 infection incidence and adjusting for potential confounding variables as listed above.

Let *U*_*it*_ be the number of deaths not coded to COVID-19 in state *i* and month *t, i =* 1, …, *N, t =* 1, …, *T*.

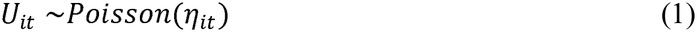

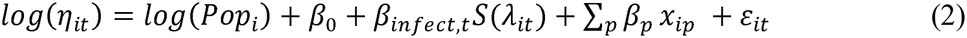

- *Pop*_*i*_ is the population size (aged 65 and above) in the *i*-th state.
- *S* is the forward shift operator^28^, i.e., *S(λ*_*it*_*) = f*_*infect*_ *\* λ*_*it*_ *+ (1 – f*_*infect*_*) \* λ*_*i,t*-1_, where *λ*_*it*_ is the underreporting-adjusted monthly incidence of SARS-CoV-2 infection in the same month as deaths reported, and *λ*_*i,t*-1_ is the corresponding incidence in the preceding month.
- *x*_*p*_ are potential confounding variables.
- *ε*_*it*_ are the month-state specific random effects. We considered candidate spatiotemporal structures as follows:
  1. *ε*_*it*_ is of spatiotemporal AR1(pCAR) structure (similar to the dynamic structure Zhang et al^30^ proposed but with time-varying scale parameters);
  2. *ε*_*it*_*=v* _*i*_ +*ω*_*t*_ (same as Zhang et al^31^), where *v* _*i*_ and *ω*_*t*_ are of spatial and temporal pCAR structure respectively;
  3. *ε*_*it*_ is of independent Normal distribution with time-varying scale parameter *σ* _*t*_.

Therefore, the main outcome of interest, the number of excess deaths attributable to SARS-CoV-2 infection, is calculated as:

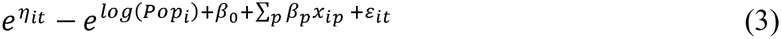

Additional details of model development and residual diagnosis are presented in Supplementary Materials to the paper (the Supplement part 2). The details of prior specification for Bayesian estimation and inference and Stan implementation are also presented in the Supplement part 2.

### Sensitivity analyses

We performed a series of comprehensive sensitivity analyses to understand how model structure and candidate covariates impact the estimation and inference of deaths attributable to COVID-19.

1. Model with reported monthly SARS-CoV-2 infection incidence assuming no underreporting (Sensitivity 1);
2. Variable selection: a reduced model with covariates selected via stepwise DIC/WAIC criteria (Sensitivity 2), and an unadjusted model with no covariates except SARS-CoV-2 incidence (Sensitivity 3);
3. Months of lag from SARS-CoV-2 infection to death: same month association only (i.e., *S*(*λ*_*t*_) = *λ*_*t*_, Sensitivity 4), or association across three months (i.e., *S*(*λ*_*t*_) = *f*_*infect*,1_ \* *λ*_*t*_ + *f*_*infect*,2_ \* *λ*_*t*-1_ + (1 - *f*_*infect*,1_ - *f*_*infect*,2_) \* *λ*_*t*-2_, Sensitivity 5);
4. Time-varying intercept: In the main model, the intercept *β* _0_ was a fixed baseline log mortality rate at reference covariate values and without SARS-CoV-2 circulation. In Sensitivity 6, this assumption was tested by allowing intercept *β* _0,*t*_ to vary monthly.
5. Structure of random effects: an additive spatial and temporal pCAR and an AR1(pCAR) structure, both with time-invariant scale parameter, as proposed by Zhang et al^30^ (Sensitivity 7 and Sensitivity 8), and an additive spatial and temporal pCAR ε_*it*_ *= ν*_*i*_ + *ω*_*t*_ with time-varying scale parameter on the spatial pCAR (Sensitivity 9);
6. Spatial confounding: Potential spatial confounding was evaluated by comparing the model with independent Normal random effects *N(0, σ*_*t*_) (Sensitivity 10) and the models with spatially structured random effects;
7. Adopted from Zhang et al^30^, a Poisson-Gamma mixture (i.e., marginal Negative Binomial distribution) was imposed on *U*_*it*_ to account for potential overdispersion (Sensitivity 11),

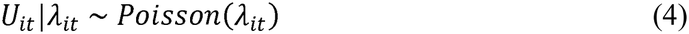

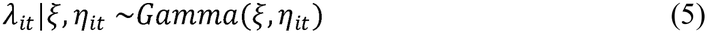

where *ξ* is the shape parameter and *η*_*it*_ is the inverse scale (i.e., rate) parameter of the Gamma distribution. Previous work from Zhang et al^30^ used Negative Binomial distribution but observed small overdispersion (i.e., large overdispersion parameter). It was also suggested that random effects in the generalized linear mixed effect models can potentially account for overdispersion^43^. Models were compared based on Deviance Information Criterion (DIC) and Widely Applicable Information Criterion (WAIC). DIC and WAIC are measures of predictive accuracy of Bayesian models where lower values are preferred, while DIC tends to favor complex model slightly.

## Results

### Descriptive information about the data

State-level covariates are summarised in Table S2. Population density varied across the 48 contiguous US states and the District of Columbia, from 6 people per square mile (1.79 at log scale) in Wyoming to 11,484 people per square mile (9.35 at log scale) in the District of Columbia. The largest proportion of the older adult population was aged 65-74 years (median [Q1, Q3]: 58.8% [57.5%, 60.0%]), and the prevalence of multiple chronic conditions was high (78.2% [76.4%, 80.5%]). The median state-level cardiovascular disease hospitalization rate was 56.4 [46.9, 62.0] per 1,000 Medicare beneficiaries^44^. Social Vulnerability Index (SVI) scores ranged from 0.11 to 0.97, with medians being around 0.5.

Figure 1 presents the total monthly reported deaths coded and not coded to COVID-19 (top) and the reported and underreporting-adjusted monthly average SARS-CoV-2 infection incidence (bottom). Reported deaths coded and not coded to COVID-19 exhibited simultaneous peaks during December 2020–January 2021 and January 2022 (Figure 1, top). The average historical monthly deaths were also higher during the winter months prior to the pandemic, indicating a seasonal pattern on all-cause mortality independent from the COVID-19 pandemic. Corresponding peaks in monthly SARS-CoV-2 infection (Figure 1, bottom) were observed in November 2020–January 2021 and January 2022, suggesting concurrent increases in reported SARS-CoV-2 infection and deaths, and deaths coded and not coded to COVID-19 during the winter of 2021 and 2022.

**Figure 1.**
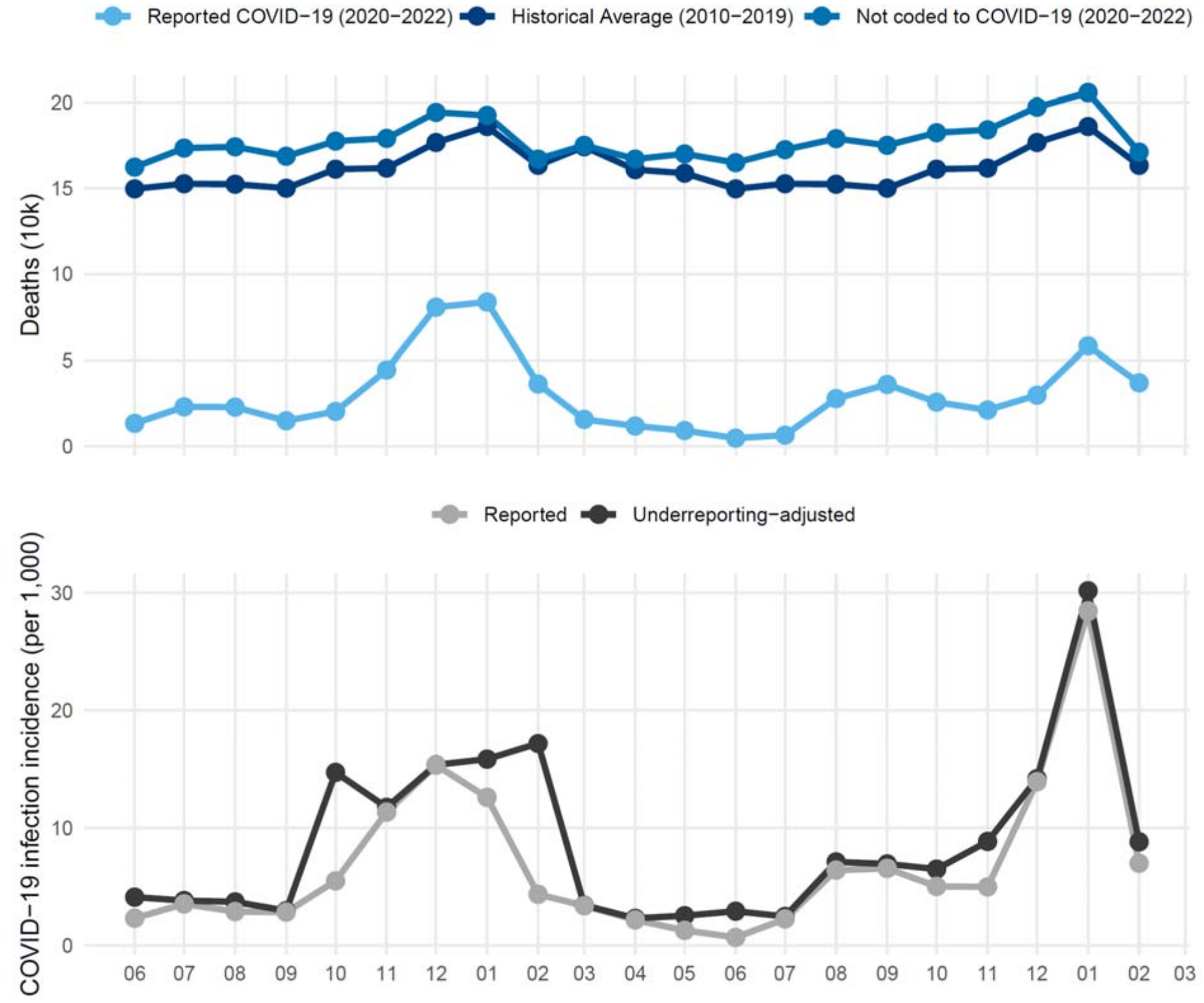
Reported monthly deaths in 10,000 (top) and average monthly SARS-COV-2 infection incidence per 1,000 (reported and underreporting-adjusted, bottom)

### Key findings of the main model

We estimated 44,350 (95% credible interval (CrI): 25,754 – 63,142) excess deaths attributable to SARS-CoV-2 infection from June 2020 to February 2022, accounting for 6.6% of the total COVID-19 deaths with the attributable deaths added in (Table 1). Negative monthly estimates for excess COVID-19 deaths suggest that, in specific months and geographic locations, reported COVID-19 deaths may have been overcounted. Combining reported and excess deaths, we estimated a total of 667,680 (95% CrI: 649,084– 686,472) COVID-19 deaths, representing 15.3% (95% CrI: 14.9% - 15.7%) of all-cause deaths during the study period. A detailed description of the model development is provided in the Supplement part 3 and Table S3.

**Table 1.** Predicted excess deaths attributable to COVID-19 by month, June 2020-Feb 2022.

| Month | Reported COVID deaths | Residual deaths<sup>1</sup> | Excess deaths attributable to COVID-19, median (95% CrI<sup>2</sup>) | Total COVID deaths (reported and excess), median (95% CrI) | % excess to total COVID deaths, median (95% CrI) | % total COVID deaths to all-cause deaths, median (95% CrI) |
|---|---|---|---|---|---|---|
| Total | 623330 | 3735756 | 44350 (25754, 63142) | 667680 (649084, 686472) | 6.6 (4.0, 9.2) | 15.3 (14.9, 15.7) |
| Jun-20 | 13391 | 162422 | 452 (-1333, 2219) | 13843 (12058, 15610) | 3.3 (-11.1, 14.2) | 7.9 (6.9, 8.9) |
| Jul-20 | 23012 | 173540 | **4469 (2242, 6573)** | 27481 (25254, 29585) | **16.3 (8.9, 22.2)** | 14.0 (12.8, 15.1) |
| Aug-20 | 22839 | 174296 | **4315 (2017, 6702)** | 27154 (24856, 29541) | **15.9 (8.1, 22.7)** | 13.8 (12.6, 15) |
| Sep-20 | 14880 | 168810 | **2881 (1073, 4735)** | 17761 (15953, 19615) | **16.2 (6.7, 24.1)** | 9.7 (8.7, 10.7) |
| Oct-20 | 20319 | 177642 | **6023 (4160, 7803)** | 26342 (24479, 28122) | **22.9 (17.0, 27.7)** | 13.3 (12.4, 14.2) |
| Nov-20 | 44423 | 179217 | **6300 (3903, 8697)** | 50723 (48326, 53120) | **12.4 (8.1, 16.4)** | 22.7 (21.6, 23.8) |
| Dec-20 | 80688 | 194362 | **6684 (2986, 10260)** | 87372 (83674, 90948) | **7.7 (3.6, 11.3)** | 31.8 (30.4, 33.1) |
| Jan-21 | 83688 | 192624 | **6503 (2406, 10301)** | 90191 (86094, 93989) | **7.2 (2.8, 11.0)** | 32.6 (31.2, 34.0) |
| Feb-21 | 36310 | 167166 | -559 (-4271, 2969) | 35751 (32039, 39279) | -1.6 (-13.3, 7.6) | 17.6 (15.7, 19.3) |
| Mar-21 | 15718 | 175184 | 1933 (-632, 4683) | 17651 (15086, 20401) | 11.0 (-4.2, 23.0) | 9.2 (7.9, 10.7) |
| Apr-21 | 11837 | 167182 | 443 (-1019, 1964) | 12280 (10818, 13801) | 3.6 (-9.4, 14.2) | 6.9 (6.0, 7.7) |
| May-21 | 9210 | 170185 | **1304 (198, 2411)** | 10514 (9408, 11621) | **12.4 (2.1, 20.7)** | 5.9 (5.2, 6.5) |
| Jun-21 | 4766 | 165061 | 551 (-359, 1446) | 5317 (4407, 6212) | 10.4 (-8.1, 23.3) | 3.1 (2.6, 3.7) |
| Jul-21 | 6525 | 172647 | 1165 (-228, 2578) | 7690 (6297, 9103) | 15.1 (-3.6, 28.3) | 4.3 (3.5, 5.1) |
| Aug-21 | 27816 | 179073 | 1550 (-172, 3241) | 29366 (27644, 31057) | 5.3 (-0.6, 10.4) | 14.2 (13.4, 15.0) |
| Sep-21 | 36059 | 175187 | **3118 (779, 5515)** | 39177 (36838, 41574) | **8.0 (2.1, 13.3)** | 18.5 (17.4, 19.7) |
| Oct-21 | 25736 | 182538 | **3454 (643, 6091)** | 29190 (26379, 31827) | **11.8 (2.4, 19.1)** | 14.0 (12.7, 15.3) |
| Nov-21 | 21156 | 184227 | 1881 (-1181, 4768) | 23037 (19975, 25924) | 8.2 (-5.9, 18.4) | 11.2 (9.7, 12.6) |
| Dec-21 | 29800 | 197373 | -884 (-3507, 1587) | 28916 (26293, 31387) | -3.1 (-13.3, 5.1) | 12.7 (11.6, 13.8) |
| Jan-22 | 58203 | 205787 | **-5248 (-10242, -59)** | 52955 (47961, 58144) | **-9.9 (-21.4, -0.1)** | 20.1 (18.2, 22.0) |
| Feb-22 | 36954 | 171233 | -1925 (-9628, 5731) | 35029 (27326, 42685) | -5.5 (-35.2, 13.4) | 16.8 (13.1, 20.5) |

1: Residual deaths: deaths not coded to COVID-19, defined as all-cause deaths excluding reported COVID-19 deaths
2: 95% CrI: 95% Credible Interval

Time-varying coefficients for the association between underreporting-adjusted SARS-CoV-2 infection incidence and deaths not coded to COVID-19 are presented in Figure 2 (dark grey). Higher SARS-CoV-2 infection incidence was associated with higher deaths not coded to COVID-19 nationally during July 2020 to January 2021, May 2021, and September to October 2021. In other months, there was insufficient evidence for a credible association between SARS-CoV-2 infection incidence and deaths not coded to COVID-19. Posterior estimate (median) of the tuning parameter *f*_*infect*_ was 0.85 (95% CrI: 0.64 – 0.99), suggesting that the same-month SARS-CoV-2 infection incidence had on average a larger predictive contribution to deaths not coded to COVID-19 than the 1-month lagged incidence. Among the population characteristics we explored, no credible association with the outcome was observed during the study period (Table S4).

**Figure 2.**
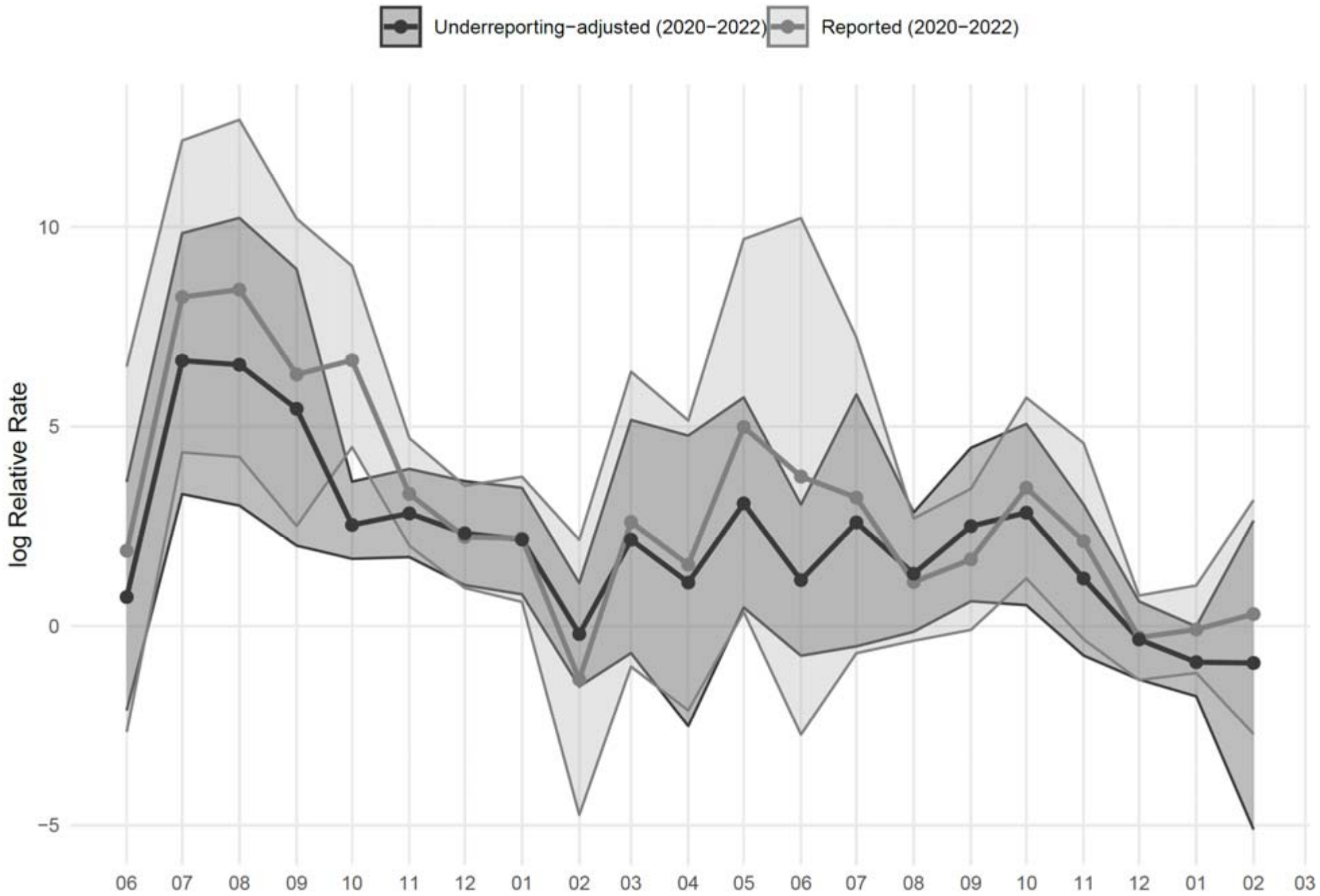
Time-varying coefficient of underreporting-adjusted (darker shade) and reported (lighter shade) monthly SARS-COV-2 infection incidence on natural deaths, median (95% CrI)

Effect modifications were examined for state-level MCC prevalence and age distribution on the relationship between SARS-CoV-2 infection incidence and deaths not coded to COVID-19. The estimated interaction between of state-level MCC prevalence and infection was not statistically credible (posterior median per 1% MCC = −0.11, 95% CrI: −0.20, 0.02). The interaction term between age distribution and infection was also not statistically credible. The model incorporating MCC prevalence or age distribution as effect modifier yielded lower or similar DIC and WAIC to the main analysis (Table 2), and inclusion of the MCC interaction slightly shifted the estimated main effects. Given the wide credible interval and the small differences in resulting model fits, the models with interactions are presented here as exploratory sensitivity analyses.

**Table 2.** Deviance Information Criterion (DIC) and Widely Applicable Information Criterion (WAIC) for main model and sensitivity analysis.

| Model | Deviance | pD | DIC | WAIC |
|---|---|---|---|---|
| **Main** | **10934** | **456** | **11390** | **11182** |
| Potential effect modifier |  |  |  |  |
| Multiple chronic condition rate | 10932 | 456 | 11388 | 11180 |
| Age distribution | 10935 | 457 | 11392 | 11184 |
| Sensitivity 1, no underreporting | 10934 | 457 | 11392 | 11183 |
| Sensitivity 2, reduced | 10933 | 457 | 11391 | 11182 |
| Sensitivity 3, unadjusted | 10933 | 456 | 11389 | 11182 |
| Sensitivity 4, infection same month only | 10936 | 455 | 11392 | 11186 |
| Sensitivity 5, infection lag 2 months | 10935 | 455 | 11390 | 11183 |
| Sensitivity 6, time-varying intercept | 10930 | 461 | 11391 | 11179 |
| Sensitivity 7, time-invariant additive RE | 13690 | 89 | 13780 | 14067 |
| Sensitivity 8, time-invariant AR1 RE | 10879 | 644 | 11524 | 11154 |
| Sensitivity 9, time-varying additive RE | 10907 | 963 | 11869 | 11220 |
| Sensitivity 10, i.d. Normal RE | 10915 | 959 | 11875 | 11232 |
| Sensitivity 11, NB distribution | 11823 | 224 | 12047 | 11926 |

AR1: first-order autoregressive structure
RE: random effects
i.d.: independently distributed
NB: negative binomial

Figure 3 presents the spatial heterogeneity of the estimated total COVID-19 death rates (top) and the proportions of excess deaths attributable to SARS-CoV-2 infection (bottom). Spatial heterogeneity varied temporally across months (Supplementary Figure S1). Total estimated COVID-19 death rates exceeded 17.0 per 1,000 individuals in six states (Oklahoma, North Dakota, Missouri, Tennessee, South Dakota, and Ohio), while one state (Vermont) had a COVID-19 death rate below 5.0 per 1,000. Regionally, the lowest estimated COVID-19 death rates were concentrated in the Northeastern and Northwestern United States. The estimated proportion of excess deaths attributable to SARS-CoV-2 infection to total COVID-19 deaths also demonstrated substantial state-level variation, ranging from 1.2% in Texas to 11.6% in Utah.

**Figure 3.**
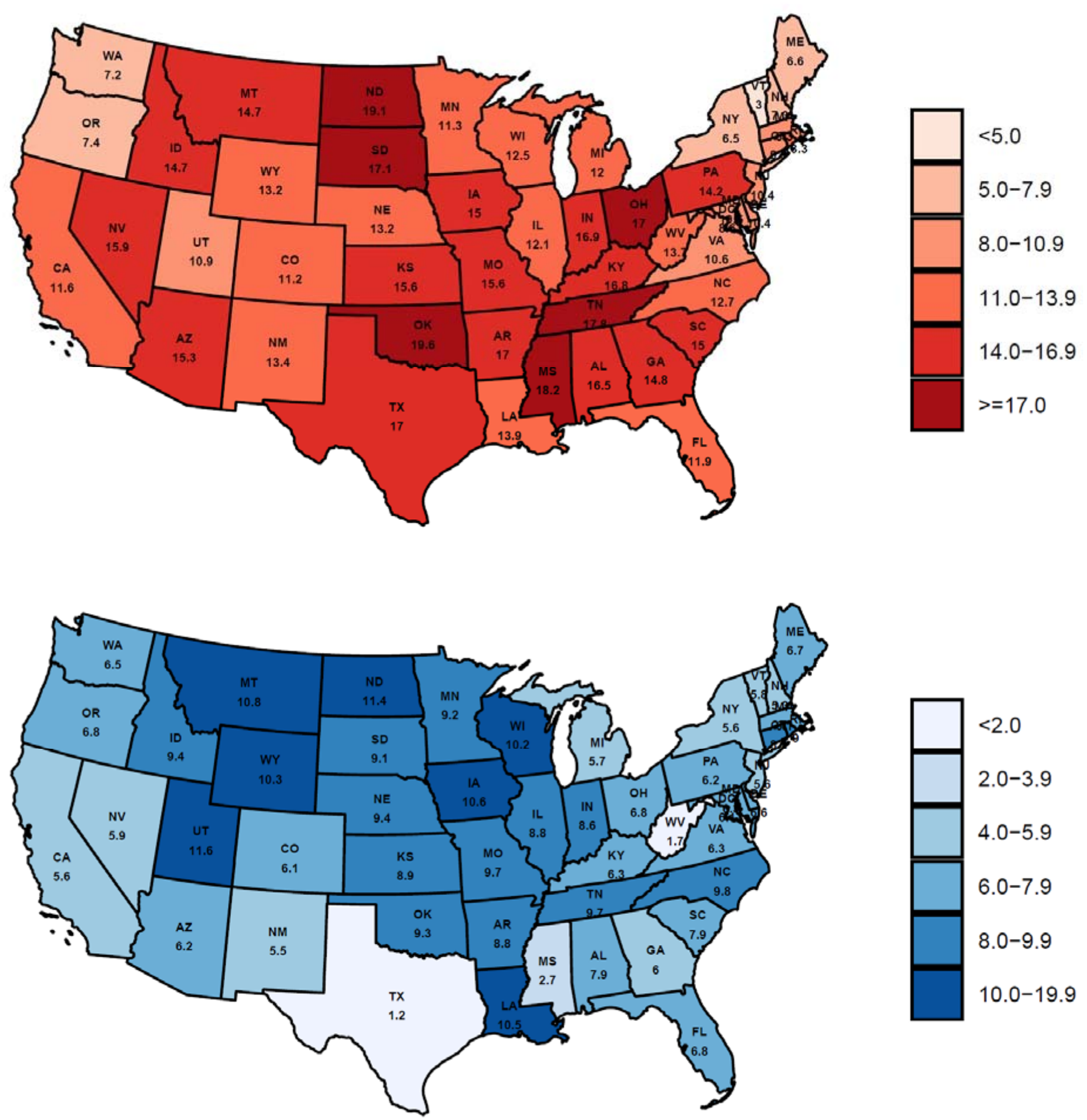
State-level maps of estimated median total COVID-19 death rate (reported + excess) per 1,000 population (top) and percent of excess deaths attributable to SARS-CoV-2 infection to total COVID-19 deaths (bottom) from June 2020 to February 2022 among people aged 65+ years

### Summary of the sensitivity analyses

Our sensitivity analyses evaluated the sensitivity/robustness of our results with respect to (1) the (fixed) regression part of the model specifications (e.g., variable selection, infection-to-death lag time in months, and the incorporation of underreporting adjustments), (2) the structure and prior specifications of the random effects (e.g., the AR1(pCAR) or additive random effects prior specifications and/or parameterizations), and (3) the data model (likelihood) specifications (Poisson vs Negative Binomial). Table 2 presents goodness-of-fit metrics (Deviance, DIC, and WAIC), and Table S5 provides posterior estimates of COVID-19-attributable deaths and mortality rates.

#### The regression part of the model specifications

Comparing models utilizing reported (Sensitivity 1) versus underreporting-adjusted SARS-CoV-2 infection incidence, we found that the two models demonstrated comparable goodness-of-fit performance (the main model led to marginally but consistent smaller DIC and WAIC, see Table 2) and similar temporal trends of the regression coefficients (Figure 2). The underreporting-adjusted model provided slightly lower and more smoothed estimates of excess COVID-19 deaths compared to the unadjusted model (Table S5).

The reduced model with selected covariates (Sensitivity 2) and the unadjusted model without covariates (Sensitivity 3) yielded DIC and WAIC values similar to those of the main model (Table 2). Predictions of COVID-19 attributable deaths and mortality rates were consistent across Sensitivity 2 and 3 (Table S5). Sensitivity analyses evaluating the lag time from the report of SARS-CoV-2 infection to deaths (Sensitivities 4 and 5) showed comparable fit to the main model.

The results of Sensitivity 6 (i.e., the model with time-varying intercepts) were comparable to the main model in terms of model goodness-of-fit and posterior estimates, suggesting that the baseline log mortality rate was stable during the study period.

#### The structure and prior specifications of the random effects

Sensitivities 7 and 8 evaluated the additive and dynamic AR1(pCAR) random effects models with a single time-invariant scale parameter, whereas the Sensitivity 9 compared the additive model to the main model, both with time-varying scale parameters. In terms of model fitting, the dynamic models outperformed the additive model in either case of time-invariant or time-varying scale parameters, and the models with the time-varying scale parameters outperformed their counterparts with a time-invariant scale parameter. Of note, the structure and prior specifications of the random effects considered here also had a substantial impact on the estimated effects of the regression coefficients, resulting in different estimated effects of infection rates and the estimated excess deaths attributable to COVID-19 infection. Our analyses suggested that among the random effects prior choices considered, the AR(1) pCAR dynamic specification of the spatiotemporal random effects with monthly varied scale parameters (i.e. the main model) provided the most appropriate structure for the study data.

Compared to the main model, the Sensitivity 10 model (i.e., the model with independent random effects, also a non-spatial model) once again led to different estimated effects of infection rates on death rates (not coded to COVID-19) and a different temporal trend of the infection-death association, with higher DIC and WAIC. Notable differences in the estimated regression coefficients were also observed between the spatial and non-spatial models, suggesting the presence of unmeasured (spatial) confounding.

In summary, the above-mentioned sensitivity analyses showed that the estimated excess deaths can be highly sensitive to the random effects prior specifications and/or parameterisations.

#### Poisson vs Negative Binomial data distribution

Sensitivity 11 applied Zhang et al.’s Poisson-Gamma mixture model (marginal Negative Binomial distribution) to account for potential overdispersion. Results showed that the estimated overdispersion parameter was large (ξ=1122, 95% CrI: 1108 – 1244) and both DIC and WAIC increased substantially. The results suggest that the Poisson model was more appropriate for the present data. The two likelihood specifications led to some differences in the estimated excess death attributable to COVID-19 infection, although the estimated temporal trends were similar.

## Discussion

Building on the works of Iuliano et al^1^ and Zhang et al^30,31^, this study developed a Bayesian spatiotemporal model to estimate excess deaths attributable to COVID-19 with underreporting-adjusted SARS-CoV-2 infection incidence, controlling for state-level population characteristics. Our analyses suggested evidence of an association between the spatiotemporal SARS-CoV-2 infection incidence rates and the rates of deaths not coded to COVID-19, indicating that COVID-19 was associated with an elevated risk of residual mortality among older populations. As an extension to the Iuliano et al^1^ and Zhang et al^30,31^ works, the present study replaced test positivity with underreporting-adjusted infection incidence to address its sensitivity to testing policy. Comparing this exposure against reported lab-confirmed incidence (i.e., results of main model and the sensitivity model 1), the two models fit the data comparably well and yielded similar temporal trends in the regression coefficients; the underreporting-adjusted (main) model produced slightly lower and more smoothed estimates of excess deaths. In our setting, excess mortality estimates were relatively robust to the choice between reported and underreporting-adjusted incidence. We recommend the adjusted measure where available, as it accounts for changes in testing policy over time. Reported incidence may be a reasonable alternative but should be interpreted cautiously when testing eligibility changes substantially. This study offers new insights into the sensitivities of posterior estimation and inference on excess deaths attributable to COVID-19 infection to the random effects prior specifications and parameterisations, shedding light on the need for careful considerations of the random effects prior specification and parametrisation and for adequate assumption of the data likelihood under the proposed model framework of Iuliano et al^1^ and Zhang et al^30,31^.

The association between SARS-CoV-2 infection and deaths not coded to COVID-19 was consistently positive from July 2020 to January 2021 (inclusive), leading to noteworthy and significant excess deaths over the mentioned seven months period. Of note, the strength and evidence of the association varied over time, exhibiting non-linear trends in the varying monthly estimates of the association and therefore excess deaths, with an overall decreasing trend especially from February 2021 to February 2022. Several factors likely contributed to the non-linear and decreasing trends during the study period. First, tracking and recording of COVID-19 mortality data improved substantially during 2021 and 2022. Throughout 2020, over 70% of COVID-19 death records required manual coding from plain-text medical judgements^45^. By June 2021, roughly 80% of records were auto-coded on receipt^45^, reducing reporting delays and miscoding. Furthermore, the association between SARS-CoV-2 infection and death can be alleviated over time. The US COVID-19 vaccination program launched in December 2020, with eligibility expanding to adults aged 65 years and older in January 2021^46^. By March 2021, national first-dose coverage among this age group reached 53%. Real-world studies have shown that vaccines highly effectively prevent severe health outcomes and deaths, lowering the overall infection-fatality ratio^47–51^. Vaccination likely contributed to this attenuation, but our data did not permit a formal evaluation of vaccination as an effect modifier. Doses administered per capita is an unreliable proxy for population immunity, as raw dose counts can misrepresent the number of successfully immunised individuals depending on healthcare infrastructure and logistics^52^. Any such modification is also likely to be non-linear and time-varying, given viral evolution and strain-specific infection-fatality ratios across the study period^53^. Rigorously quantifying the effect of vaccination on COVID-19 mortality requires cohort data linking individual infection, vaccination status, and downstream outcomes.

Zhang et al^31^ estimated 94,648 unrecognized COVID-19 deaths among age groups aged 65 and above (based on weekly data of March 22^nd^, 2020 – July 3^rd^, 2022), compared with our estimate of 44,350 (based on the monthly data of June 2020 – February 2022). In addition to the modestly different mortality data analysed in the two studies, several other differences in study designs and the methods of analyses may account for the gap. One potential reason for this discrepancy is that we measured SARS-CoV-2 circulation with infection incidence instead of test positivity, derived from CDC surveillance cases with confirmatory laboratory evidence^36^ among the at-risk population, which may have reduced clinical subjectivity and denominator noise. Furthermore, random effects specification differed. Zhang et al.^31^ utilized additive spatial and temporal random effects with time-invariant scale parameters, consistent with their earlier findings^30^ that an additive structure outperformed AR1(pCAR) in weekly data. Our monthly data analyses suggested that the AR1(pCAR) dynamic structure yielded a much better fit (based on both the DIC and WAIC results) than the additive structure, and allowing monthly varying scale parameters further improved the model fit. Our specification of monthly varying scale parameters made a more flexible assumption that both the infection fatality ratio and the underlying uncertainty of deaths (not coded to COVID-19) may fluctuate over time. Still, we note that favourable choice of spatiotemporal random effects prior structure and/or parameterization may vary on a case-by-case base, depending on the data structure and the underlying spatiotemporal disease rate patterns, trends, and heterogeneities.

This study is based on publicly available state-month data, which are inherently insufficient for capturing short-term fluctuations. However, fine-grained infection and mortality data for specific subpopulations are frequently inaccessible for public use due to privacy concerns. Our study demonstrates the potential of utilizing aggregated public data to infer estimates relevant for public health. Although this study was conducted retrospectively, the methods may be adapted to an emerging pathogen of public health concern with underreported cases. Despite our efforts to include demographic, socioeconomic, and health covariates as potential confounders and effect modifiers, unmeasured confounding undoubtedly still existed, potentially leading to biased estimates. These covariates were available only at the state level and measured pre-pandemic, so they cannot capture within-state or individual-level heterogeneity, and part of their contribution may have been absorbed by the spatial random effects. Finer-grained (e.g., county- or individual-level) data would be required to reduce residual confounding more meaningfully. Because this research utilizes an ecological study design focused on older adults in the United States, extra caution must be exercised when transferring the knowledge to other regions or demographic populations. To avoid ecological fallacy, these population-level conclusions should not be directly extrapolated to the individual level. Our model did not account for the impact of other infectious diseases co-circulating during the study period, such as influenza and respiratory syncytial virus. Mortality driven by co-circulating infectious diseases may be erroneously attributed to COVID-19 if their transmission dynamics are collinear, resulting in an overestimation of COVID-19-attributable deaths. Future efforts on modeling mortality attributable to the co-circulation of multiple pathogens are encouraged to provide a more comprehensive understanding of the overall health burden during the COVID-19 pandemic.

## Data Availability

All data produced in the present study are available upon reasonable request to the authors.

## Funding

This research did not receive any specific grant from funding agencies in the public, commercial, or not-for-profit sectors.

## Declaration of interests

The authors declare that they have no known competing financial interests or personal relationships that could have appeared to influence the work reported in this paper.

## Data availability

All data utilized in this study are publicly available. A comprehensive list of all data sources, including the specific datasets, hosting organizations, and direct access links (or DOIs), is provided in Supplementary Table 1.

## Declaration of generative AI and AI-assisted technologies in the manuscript preparation process

Claude Opus 5.5 was used for language and grammar editing only. The authors reviewed and edited the content as needed and take full responsibility for the content of the published article.

## Notes

### Competing Interest Statement

The authors have declared no competing interest.

## References

1. Iuliano AD, Chang HH, Patel NN, et al. Estimating under-recognized COVID-19 deaths, United States, march 2020-may 2021 using an excess mortality modelling approach. The Lancet Regional Health - Americas. 2021;1:100019. doi:10.1016/J.LANA.2021.100019

2. Désesquelles A, Salvatore MA, Frova L, et al. Revisiting the mortality of France and Italy with the multiple-cause-of-death approach. Demogr Res. 2010;23:771–806. doi:10.4054/DemRes.2010.23.28

3. Naghavi M, Makela S, Foreman K, O’Brien J, Pourmalek F, Lozano R. Algorithms for enhancing public health utility of national causes-of-death data. Popul Health Metr. 2010;8(1). doi:10.1186/1478-7954-8-9

4. Msemburi W, Karlinsky A, Knutson V, Aleshin-Guendel S, Chatterji S, Wakefield J. The WHO estimates of excess mortality associated with the COVID-19 pandemic. Nature. 2022;613(7942):130. doi:10.1038/s41586-022-05522-2

5. Noufaily A, Enki DG, Farrington P, Garthwaite P, Andrews N, Charlett A. An improved algorithm for outbreak detection in multiple surveillance systems. Stat Med. 2013;32(7):1206–1222. doi:10.1002/sim.5595

6. Farrington CP, Andrews NJ, Beale AD, Catchpole MA. A Statistical Algorithm for the Early Detection of Outbreaks of Infectious Disease. J R Stat Soc Ser A Stat Soc. 1996;159(3):547–563. doi:10.2307/2983331

7. Paglino E, Stokes AC. Excess Mortality as a Tool to Monitor the Evolution of Health Emergencies: Choices, Challenges, and Future Directions. Am J Public Health. 2024;114(6):583. doi:10.2105/AJPH.2024.307661

8. Janke AT, Mei H, Rothenberg C, Becher RD, Lin Z, Venkatesh AK. Analysis of Hospital Resource Availability and COVID-19 Mortality Across the United States. J Hosp Med. 2021;16(4):211–214. doi:10.12788/jhm.3539

9. Birkmeyer JD, Barnato A, Birkmeyer N, Bessler R, Skinner J. The Impact Of The COVID-19 Pandemic On Hospital Admissions In The United States. Health Aff (Millwood). 2020;39(11):2010–2017. doi:10.1377/hlthaff.2020.00980

10. Maringe C, Spicer J, Morris M, et al. The impact of the COVID-19 pandemic on cancer deaths due to delays in diagnosis in England, UK: a national, population-based, modelling study. Lancet Oncol. 2020;21(8):1023–1034. doi:10.1016/S1470-2045(20)30388-0

11. Czeisler MÉ, Marynak K, Clarke KEN, et al. Delay or Avoidance of Medical Care Because of COVID-19–Related Concerns — United States, June 2020. MMWR Morb Mortal Wkly Rep. 2022;69(36):1250–1257. doi:10.15585/mmwr.mm6936a4

12. Gregg EW, Sophiea MK, Weldegiorgis M. Diabetes and COVID-19: Population Impact 18 Months Into the Pandemic. Diabetes Care. 2021;44(9):1916–1923. doi:10.2337/dci21-0001

13. Lai AG, Pasea L, Banerjee A, et al. Estimated impact of the COVID-19 pandemic on cancer services and excess 1-year mortality in people with cancer and multimorbidity: near real-time data on cancer care, cancer deaths and a population-based cohort study. BMJ Open. 2020;10(11). doi:10.1136/bmjopen-2020-043828

14. Wakefield J, Knutson V. Excess Mortality Estimation. Annu Rev Stat Appl. 2025;12(1):45–68. doi:10.1146/ANNUREV-STATISTICS-112723-034236/CITE/REFWORKS

15. Dong E, Du H, Gardner L. An interactive web-based dashboard to track COVID-19 in real time. Lancet Infect Dis. 2020;20(5):533–534. doi:10.1016/S1473-3099(20)30120-1

16. CDC COVID Data Tracker: Home. Accessed September 18, 2022. https://covid.cdc.gov/covid-data-tracker/#datatracker-home

17. Bobrovitz N, Arora RK, Cao C, et al. Global seroprevalence of SARS-CoV-2 antibodies: A systematic review and meta-analysis. PLoS One. 2021;16(6). doi:10.1371/JOURNAL.PONE.0252617

18. Angulo FJ, Finelli L, Swerdlow DL. Estimation of US SARS-CoV-2 Infections, Symptomatic Infections, Hospitalizations, and Deaths Using Seroprevalence Surveys. JAMA Netw Open. 2021;4(1):e2033706–e2033706. doi:10.1001/JAMANETWORKOPEN.2020.33706

19. Axfors C, Pezzullo AM, Contopoulos-Ioannidis DG, Apostolatos A, Ioannidis JPA. Differential COVID-19 infection rates in children, adults, and elderly: Systematic review and meta-analysis of 38 pre-vaccination national seroprevalence studies. J Glob Health. 2023;13:6004. doi:10.7189/JOGH.13.06004

20. Flaxman S, Mishra S, Gandy A, et al. Estimating the effects of non-pharmaceutical interventions on COVID-19 in Europe. Nature 2020 584:7820. 2020;584(7820):257–261. doi:10.1038/s41586-020-2405-7

21. Levin AT, Hanage WP, Owusu-Boaitey N, Cochran KB, Walsh SP, Meyerowitz-Katz G. Assessing the age specificity of infection fatality rates for COVID-19: systematic review, meta-analysis, and public policy implications. Eur J Epidemiol. 2020;35(12):1123–1138. doi:10.1007/s10654-020-00698-1

22. Horby P, Lim WS, Emberson JR, et al. Dexamethasone in Hospitalized Patients with Covid-19. N Engl J Med. 2021;384(8):693–704. doi:10.1056/NEJMOA2021436

23. Reed C, Chaves SS, Kirley PD, et al. Estimating Influenza Disease Burden from Population-Based Surveillance Data in the United States. PLoS One. 2015;10(3):e0118369. doi:10.1371/journal.pone.0118369

24. Dushoff J, Plotkin JB, Viboud C, Earn DJD, Simonsen L. Mortality due to influenza in the United States--an annualized regression approach using multiple-cause mortality data. Am J Epidemiol. 2006;163(2):181–187. doi:10.1093/aje/kwj024

25. Thompson WW, Shay DK, Weintraub E, Cox N, Anderson LJ, Fukuda K. Mortality associated with influenza and respiratory syncytial virus in the United States. JAMA. 2003;289(2):179–186. doi:10.1001/jama.289.2.179

26. Nielsen J, Krause TG, Mølbak K. Influenza_Jassociated mortality determined from all_Jcause mortality, Denmark 2010/11_J2016/17: The FluMOMO model. Influenza Other Respir Viruses. 2018;12(5):591. doi:10.1111/irv.12564

27. Wu P, Goldstein E, Ho LM, et al. Excess Mortality Associated With Influenza A and B Virus in Hong Kong, 1998–2009. J Infect Dis. 2012;206(12):1862. doi:10.1093/infdis/jis628

28. Goldstein E, Viboud C, Charu V, Lipsitch M. Improving the estimation of influenza-related mortality over a seasonal baseline. Epidemiology. 2012;23(6):829. doi:10.1097/EDE.0b013e31826c2dda

29. Pérez-Ríos M, Rey-Brandariz J, Galán I, et al. Methodological guidelines for the estimation of attributable mortality using a prevalence-based method: the STREAMS-P tool. J Clin Epidemiol. 2022;147(6):101–110. doi:10.1016/j.jclinepi.2022.03.016

30. Zhang Y, Chang HH, Iuliano AD, Reed C. Application of Bayesian spatial-temporal models for estimating unrecognized COVID-19 deaths in the United States. Spat Stat. 2022;50. doi:10.1016/J.SPASTA.2021.100584

31. Zhang Y, Chang HH, Iuliano AD, Reed C. A Bayesian spatial-temporal varying coefficients model for estimating excess deaths associated with respiratory infections. J R Stat Soc Ser A Stat Soc. 2025;188(3):843–858. doi:10.1093/jrsssa/qnae079

32. Lei J, MacNab Y. Bayesian hierarchical spatiotemporal models for prediction of (under)reporting rates and cases: COVID-19 infection among the older people in the United States during the 2020–2022 pandemic. Spat Spatiotemporal Epidemiol. 2024;49:100658. doi:10.1016/J.SSTE.2024.100658

33. R: The R Project for Statistical Computing. Accessed May 10, 2022. https://www.r-project.org/

34. Stan - Stan. Accessed May 10, 2022. https://mc-stan.org/

35. COVID-19 Coding and Reporting Guidance - National Vital Statistics System. Accessed June 5, 2026. https://www.cdc.gov/nchs/covid19/coding-and-reporting.htm

36. Coronavirus Disease 2019 (COVID-19) 2021 Case Definition | CDC. Accessed May 18, 2026. https://ndc.services.cdc.gov/case-definitions/coronavirus-disease-2019-2021/

37. Verity R, Okell LC, Dorigatti I, et al. Estimates of the severity of coronavirus disease 2019: a model-based analysis. Lancet Infect Dis. 2020;20(6):669–677. doi:10.1016/S1473-3099(20)30243-7

38. Chen J, Jin Song J, Stamey JD. A Bayesian Hierarchical Spatial Model to Correct for Misreporting in Count Data: Application to State-Level COVID-19 Data in the United States. Int J Environ Res Public Health. 2022;19:3327. doi:10.3390/ijerph19063327

39. Alyammahi SK, Abdin SM, Alhamad DW, Elgendy SM, Altell AT, Omar HA. The dynamic association between COVID-19 and chronic disorders: An updated insight into prevalence, mechanisms and therapeutic modalities. Infection, Genetics and Evolution. 2020;87:104647. doi:10.1016/J.MEEGID.2020.104647

40. Social Vulnerability Index | Place and Health - Geospatial Research, Analysis, and Services Program (GRASP) | ATSDR. Accessed June 9, 2025. https://www.atsdr.cdc.gov/place-health/php/svi/index.html

41. Newman D, Tong M, Levine E, Kishore S. Prevalence of multiple chronic conditions by U.S. state and territory, 2017. PLoS One. 2020;15(5):e0232346. doi:10.1371/JOURNAL.PONE.0232346

42. Behavioral Risk Factor Surveillance System. Accessed May 2, 2026. https://www.cdc.gov/brfss/index.html

43. Breslow NE, Clayton DG. Approximate Inference in Generalized Linear Mixed Models. J Am Stat Assoc. 1993;88(421):9–25. doi:10.1080/01621459.1993.10594284

44. Interactive Atlas of Heart Disease and Stroke. Accessed May 19, 2026. https://heart-stroke-atlas.cdc.gov/

45. Ahmad FB, Anderson RN, Knight K, Rossen LM, Sutton PD. Advancements in the National Vital Statistics System to Meet the Real-Time Data Needs of a Pandemic. Am J Public Health. 2021;111(12):2133–2140. doi:10.2105/AJPH.2021.306519

46. Diesel J, Sterrett N, Dasgupta S, et al. COVID-19 Vaccination Coverage Among Adults — United States, December 14, 2020–May 22, 2021. 2021;70(25):922. doi:10.15585/MMWR.MM7025E1

47. Chung H, He S, Nasreen S, et al. Effectiveness of BNT162b2 and mRNA-1273 covid-19 vaccines against symptomatic SARS-CoV-2 infection and severe covid-19 outcomes in Ontario, Canada: test negative design study. BMJ. 2021;374:19. doi:10.1136/BMJ.N1943

48. Mohammed I, Nauman A, Paul P, et al. The efficacy and effectiveness of the COVID-19 vaccines in reducing infection, severity, hospitalization, and mortality: a systematic review. Hum Vaccin Immunother. 2022;18(1):2027160. doi:10.1080/21645515.2022.2027160

49. Xu K, Wang Z, Qin M, et al. A systematic review and meta-analysis of the effectiveness and safety of COVID-19 vaccination in older adults. Front Immunol. 2023;14:1113156. doi:10.3389/FIMMU.2023.1113156/TEXT

50. Kadir NA, Andarin MD. THE EFFECTIVENESS OF COVID-19 VACCINES AMONG ELDERLY: A SYSTEMATIC REVIEW. International Journal of Infectious Diseases. 2023;134:S18. doi:10.1016/J.IJID.2023.05.062

51. Hashan MR, Smoll N, Chapman G, et al. Epidemiology of COVID-19 outbreaks in aged care facilities during postvaccine period: a systematic review and meta-analysis. BMJ Open. 2024;14(3):e073555. doi:10.1136/BMJOPEN-2023-073555

52. Duggar C, Santoli JM, Noblit C, Moore LB, El Kalach R, Bridges CB. U.S. COVID-19 vaccine distribution strategies, systems, performance, and lessons learned, December 2020 –May 2023. Vaccine. 2024;42(Suppl 3):125703. doi:10.1016/J.VACCINE.2024.02.020

53. Hughes TD, Subramanian A, Chakraborty R, et al. The effect of SARS-CoV-2 variant on respiratory features and mortality. Scientific Reports 2023 13:1. 2023;13(1):4503-. doi:10.1038/s41598-023-31761-y

