## Supplemental materials for "Spatiotemporal modeling of excess deaths attributable to underreporting adjusted SARS-CoV-2 infection among USA state-level older populations"

### Supplementary Materials

**Supplement part 1: Data sources and descriptive statistics**

Table S1 explains the sources from which the data analysed in the present study were put together. Table S2 presents the basic descriptive statistics of the key (time-invariant) covariates.

Table S1 Data sources

| Variable | Time frame | Spatial level | Source |
| --- | --- | --- | --- |
| New reported COVID-19 cases, age ≥ 65 | January 2020 – March 2022, monthly | Individual with state and county, US | CDC, COVID-19 Case Surveillance Public Use Data with Geography, <https://data.cdc.gov/Case-Surveillance/COVID-19-Case-Surveillance-Public-Use-Data-with-Ge/n8mc-b4w4> |
| Reported COVID-19 death, age ≥ 65 | March 2020 – March 2022, monthly | State, US | CDC, National Center for Health Statistics, <https://data.cdc.gov/NCHS/Provisional-COVID-19-Deaths-by-Sex-and-Age/9bhg-hcku> |
| Total deaths, age ≥ 65 | March 2020 – March 2022, monthly | State, US | CDC, National Center for Health Statistics, <https://data.cdc.gov/NCHS/Provisional-COVID-19-Deaths-by-Sex-and-Age/9bhg-hcku> |
| 1^st^, 2^nd^, booster dose vaccine administrated per capita, age ≥ 65 | December 13, 2020 – March 31, 2022, daily | County, US | CDC, <https://data.cdc.gov/Vaccinations/COVID-19-Vaccinations-in-the-United-States-County/8xkx-amqh> |
| Population age distribution (by 10 years) | 2020 | State, US | US Census Bureau |
| Prevalence of multiple (>=2) chronic conditions* | 2017 | State, US | Behavioral Risk Factor Surveillance System, <https://www.cdc.gov/brfss/index.html>; Newman D, Tong M, Levine E, Kishore S. Prevalence of multiple chronic conditions by U.S. state and territory, 2017. PLoS One. 2020;15(5):e0232346. doi:10.1371/JOURNAL.PONE.0232346 |
| Total cardiovascular disease hospitalization rate | 2017-2019 | State | CDC, <https://nccd.cdc.gov/DHDSPAtlas/?state=County> |
| Historical mortality data | 1999-2020, monthly | State, US | CDC Wonder, <https://wonder.cdc.gov/ucd-icd10.html> |
| SVI | 2020 | County, US | CDC/ATSDR SVI, <https://www.atsdr.cdc.gov/place-health/php/svi/svi-data-documentation-download.html> |
| testing policy | March 2020 – March 2022, monthly | State, US | Oxford COVID-19 Government Response Tracker, <https://github.com/OxCGRT/covid-policy-tracker> |
| Population density | 2014-2018 estimate | State, US | US Census Bureau |
| Population size | 2020 | State, US | US Census Bureau |

*: chronic conditions collected by BRFSS: arthritis, asthma, cancer, chronic obstructive pulmonary disease (COPD), depression, diabetes, heart disease, high blood pressure, high cholesterol, kidney disease, obesity, stroke.

Table S2 Summary statistics of time-invariant covariates

| **Covariates** | **median** | **Q1, Q3** | **Min, Max** |
| --- | --- | --- | --- |
| Population density, at log scale, log square mile | 4.68 | 4.01, 5.43 | 1.79, 9.35 |
| Age distribution (65-74), % | 58.8 | 57.5, 60.0 | 54.8, 62.0 |
| Age distribution (85+), % | 11.7 | 10.9, 13.3 | 9.0, 15.7 |
| Prevalence of multiple chronic conditions (MCC), % | 78.2 | 76.4, 80.5 | 72.0, 85.6 |
| Total cardiovascular disease hospitalization rate, per 1,000 Medicare beneficiaries | 56.4 | 46.9, 62.0 | 37.0, 74.1 |
| SVI theme 1 -- SES | 0.46 | 0.32, 0.64 | 0.16, 0.83 |
| SVI theme 2 -- Household Characteristics | 0.43 | 0.33, 0.58 | 0.11, 0.82 |
| SVI theme 3 -- Racial and Ethnic Minority | 0.46 | 0.31, 0.68 | 0.15, 0.94 |
| SVI theme 4 -- Housing Type/ Transportation | 0.51 | 0.43, 0.58 | 0.24, 0.97 |

Q1, Q3: 25^th^ and 75^th^ percentiles of the data distribution; Min, Max: the minimum and maximum of the data distribution.

**Supplement part 2: Model development and residual diagnosis**

The purpose of the following model selection is to choose proper structure of random effects and number of months lagged between SARS-CoV-2 infection and deaths. Starting from the bivariable regression with time-varying coefficients between the same month underreporting-adjusted SARS-CoV-2 infection incidence and deaths not coded to COVID-19, we evaluated the model fitting (DIC and WAIC) among three random effects structures: AR1(pCAR), additive spatial and temporal pCAR, and independent Normal. We then compared DIC and WAIC for including lag-1-month and lag-2-month infection incidence as the exposure of interest. We visually inspected the plots of residuals (i.e., fitted – observed deaths not coded to COVID-19) and random effects by month to examine the temporal pattern captured by random effects and not captured by the model.

As shown in Table S3, incorporating random effects with a temporally evolving spatial conditional autoregressive (CAR) structure yielded the lowest DIC and WAIC among the three spatial structures evaluated. Models incorporating same-month, lag-1-month, and lag-2-month SARS-CoV-2 infection incidence demonstrated similar DIC and WAIC values. The final main model is specified with AR1(pCAR) random effects and utilizes same-month and lag-1-month underreporting-adjusted SARS-CoV-2 infection incidence as predictors, adjusting for all potential confounders.

As shown in Figure S1, residuals by month showed reasonable homoscedasticity and no visible pattern of seasonality. Figure S2 showed temporal patterns captured by the spatiotemporally structured random effects. Given that the historical average all-cause deaths also showed peaks during winter months, this modeling result aligned with our assumption that the seasonality in deaths was driven by unmeasured factors that vary spatiotemporally. We noticed two states with consistent outlier random effects: among the 49 states across all months, the New York State had the lowest random effects and District of Columbia had the highest random effects. The state level random effects are all negative (with the exception of two).

**Supplement part 3: Bayesian estimation and inference -- Prior specification and Stan implementation**

All models were fitted as Bayesian generalized linear mixed models with spatiotemporal random effects, implemented in Stan via R version 4.3.1 using the R package {rstan} (version 2.32.6).

For prior specifications, weakly informative priors were assigned to all fixed-effect parameters: $\beta_{0},\beta_{p}, \beta_{infect,t}\sim$ Normal(mean=0, SD=10) for regression intercept, covariate coefficients, and monthly coefficients of SARS-CoV-2 infection incidence. The forward shift weight $f_{infect}$ and the pCAR correlation parameters $\alpha_{s}$ and $\alpha_{t}$ were constrained to the unit interval with prior Beta(1,1). The scale parameters $\sigma_{t}$ were assigned half Normal(mean=0, SD=5).

MCMC implementation. Posterior sampling used four chains of 7,000 iterations each, with the first 5,000 iterations discarded as warm-up to ensure convergence achieved for all models, yielding 2,000 post-warm-up draws per chain and 10,000 draws in total for posterior estimation and inference. Chains were initialized at 0 for regression coefficients and arbitrary number within the prior range for other parameters. Convergence was assessed using $\hat{R}$ < 1.05, bulk and tail effective sample sizes, the number of divergent transitions, and visual inspection of trace plots.

Estimation and reporting. Excess death counts were obtained as the difference between posterior predictive draws under the factual and counterfactual linear predictors at each retained posterior draw. Posterior medians are reported as point estimates, and posterior standard deviations as measures of estimation and prediction uncertainty for model parameters (see Table S5). Equal-tailed 95% credible intervals (CrIs) are reported for model parameters as well as estimated excess death counts, obtained as the 2.5th and 97.5th posterior percentiles.

Table S3 Additional DIC and WAIC for model selection

| Model | Deviance | pD | DIC | WAIC |
| --- | --- | --- | --- | --- |
| **Same month infection, no covariates, AR1(pCAR)** | **10934** | **454** | **11389** | **11183** |
| Same month infection, no covariates, S.pCAR + T.pCAR | 13688 | 90 | 13778 | 14065 |
| Same month infection, no covariates, independent Normal | 10892 | 987 | 11879 | 11199 |
| Lag 1 month infection, no covariates, AR1(pCAR) | 10925 | 474 | 11399 | 11174 |
| **Same + lag 1 month infection, no covariates, AR1(pCAR)** | **10933** | **456** | **11389** | **11182** |
| Same + lag 1 + lag 2 month infection, no covariates, AR1(pCAR) | 10935 | 454 | 11389 | 11183 |
| **Same + lag 1 month infection, with covariates, AR1(pCAR)** | **10934** | **456** | **11390** | **11182** |

Table S4 Sensitivity analysis: Posterior predictions of monthly COVID-19 attributable deaths, median, 95% credible interval (95% CrI), bold font: 95% CrIs do not include zero (for the indicated models)

| Analysis | 1 | 2 | 3 | 4 | 5 | 6 |
| --- | --- | --- | --- | --- | --- | --- |
| Total | 48318 (30802, 65751) | 44188 (25295, 63503) | 44962 (26062, 64007) | 40223 (23278, 56568) | 46061 (29569, 62721) | 45708 (27371, 64113) |
| Jun-20 | 679 (-961, 2313) | 366 (-1469, 2127) | 468 (-1333, 2211) | 235 (-1502, 1855) | 315 (-1364, 2026) | 537 (-1281, 2250) |
| Jul-20 | **4677 (2495, 6734)** | **4400 (2140, 6550)** | **4484 (2233, 6564)** | **4184 (2064, 6184)** | **3845 (1740, 5943)** | **4322 (2166, 6453)** |
| Aug-20 | **4530 (2308, 6798)** | **4295 (2018, 6740)** | **4449 (2156, 6791)** | **3986 (1784, 6122)** | **3825 (1664, 6177)** | **4338 (1991, 6705)** |
| Sep-20 | **3098 (1244, 4994)** | **2887 (1011, 4723)** | **2944 (1102, 4810)** | **2574 (882, 4305)** | **2701 (1058, 4462)** | **3096 (1356, 4831)** |
| Oct-20 | **5919 (4076, 7677)** | **6052 (4184, 7837)** | **6107 (4287, 7839)** | **5797 (3990, 7490)** | **5990 (4243, 7692)** | **5862 (4154, 7538)** |
| Nov-20 | **6065 (3730, 8370)** | **6369 (3983, 8710)** | **6445 (4062, 8793)** | **6197 (3801, 8659)** | **6292 (3960, 8467)** | **6415 (3998, 8849)** |
| Dec-20 | **6264 (2699, 9726)** | **6749 (3128, 10195)** | **6791 (3170, 10247)** | **6436 (2927, 9803)** | **7200 (3722, 10531)** | **6656 (2900, 10231)** |
| Jan-21 | **5565 (1562, 9275)** | **6437 (2449, 10203)** | **6541 (2553, 10240)** | **6611 (2659, 10319)** | **7122 (3313, 10564)** | **6753 (2625, 10598)** |
| Feb-21 | -1393 (-4920, 2079) | -679 (-4443, 2956) | -597 (-4266, 2909) | -525 (-4208, 2982) | -229 (-3640, 3128) | 157 (-3662, 3760) |
| Mar-21 | 1579 (-626, 3905) | 1923 (-600, 4664) | 1963 (-637, 4800) | 1376 (-511, 3212) | 1171 (-884, 3722) | 1585 (-1015, 4396) |
| Apr-21 | 619 (-833, 2124) | 449 (-991, 1990) | 438 (-1020, 1996) | 137 (-1169, 1467) | -22 (-1080, 1171) | 542 (-932, 2035) |
| May-21 | **1257 (86, 2575)** | **1337 (218, 2455)** | **1337 (225, 2468)** | **1152 (111, 2164)** | **1059 (164, 2099)** | **1240 (145, 2346)** |
| Jun-21 | 525 (-373, 1437) | 546 (-353, 1455) | 550 (-363, 1463) | 447 (-409, 1299) | 580 (-293, 1444) | 658 (-242, 1540) |
| Jul-21 | 1080 (-226, 2347) | 1150 (-234, 2561) | 1143 (-213, 2561) | 1336 (-96, 2714) | 902 (-286, 2175) | 1045 (-335, 2429) |
| Aug-21 | 1098 (-369, 2554) | 1550 (-164, 3234) | 1525 (-190, 3207) | 1445 (-234, 3062) | 1316 (-368, 2963) | 1403 (-317, 3079) |
| Sep-21 | 1952 (-112, 3998) | **3107 (703, 5462)** | **3170 (837, 5572)** | **3140 (871, 5468)** | **3041 (893, 5310)** | **3616 (1158, 6069)** |
| Oct-21 | **3428 (1210, 5567)** | **3402 (571, 6107)** | **3477 (768, 6259)** | **3587 (891, 6155)** | **3319 (735, 5908)** | **3455 (650, 6221)** |
| Nov-21 | 1979 (-313, 4227) | 1952 (-1036, 4924) | 1815 (-1332, 4813) | 1980 (-873, 4942) | 2010 (-992, 4898) | 1773 (-1269, 4712) |
| Dec-21 | -669 (-3110, 1725) | -766 (-3356, 1655) | -898 (-3530, 1550) | -761 (-3125, 1447) | -719 (-3261, 1738) | -1081 (-3686, 1389) |
| Jan-22 | -439 (-6098, 5053) | -5296 (-10211, 232) | **-5268 (-10295, -89)** | **-5484 (-9540, -1522)** | -4059 (-9116, 1164) | **-5491 (-10372, -246)** |
| Feb-22 | 604 (-5432, 6383) | -1863 (-10111, 5553) | -1724 (-9695, 5673) | -3381 (-10545, 3371) | 497 (-6437, 6221) | -1124 (-8507, 6111) |
| Analysis | 7 | 8 | 9 | 10 | 11 |  |
| Total | 77426 (70244, 84567) | 25113 (1770, 48798) | 39192 (3615, 74954) | 91866 (60622, 122005) | 52424 (31906, 72531) |  |
| Jun-20 | -556 (-1681, 542) | **-4317 (-8415, -658)** | -3951 (-9505, 1351) | **-9006 (-12562, -5367)** | -252 (-2560, 2079) |  |
| Jul-20 | **7151 (5845, 8450)** | 1307 (-1587, 4992) | 4865 (-1957, 10825) | -97 (-4337, 4150) | **5070 (2237, 7829)** |  |
| Aug-20 | **5525 (4222, 6812)** | 2557 (-925, 6226) | 5019 (-1018, 10602) | 3043 (-1068, 6993) | **4615 (1512, 7597)** |  |
| Sep-20 | **3288 (2141, 4430)** | 2192 (-899, 5063) | 3040 (-1652, 7390) | -514 (-4313, 3189) | **2537 (26, 5068)** |  |
| Oct-20 | **7141 (6037, 8236)** | **4917 (1527, 8050)** | **7994 (3093, 12424)** | **6927 (3618, 10019)** | **7376 (4859, 9734)** |  |
| Nov-20 | **8467 (7151, 9775)** | **4830 (1047, 8763)** | **6459 (577, 12091)** | **6025 (2778, 9123)** | **6463 (3416, 9385)** |  |
| Dec-20 | **10289 (8438, 12153)** | 4607 (-659, 9933) | 8650 (-1737, 18189) | **13624 (8774, 18503)** | **7710 (2509, 12230)** |  |
| Jan-21 | **13196 (11172, 15172)** | 3905 (-2022, 10060) | 8883 (-1536, 18536) | **14402 (9697, 19094)** | **8690 (3919, 13505)** |  |
| Feb-21 | **3104 (1339, 4835)** | -2236 (-7089, 2675) | -8126 (-18063, 1588) | **-7714 (-12679, -3010)** | 96 (-4579, 4572) |  |
| Mar-21 | **1322 (405, 2245)** | 1422 (-3149, 5330) | -4353 (-13819, 3347) | -318 (-4938, 4197) | 1958 (-1289, 5297) |  |
| Apr-21 | 579 (-380, 1554) | 371 (-1964, 2775) | -1116 (-5425, 2791) | **-4416 (-8156, -816)** | -298 (-2048, 1497) |  |
| May-21 | **1266 (498, 2029)** | 1539 (-284, 3486) | 1202 (-2087, 4366) | 256 (-2056, 2624) | **1399 (36, 2716)** |  |
| Jun-21 | **1250 (531, 1959)** | 410 (-978, 1868) | 509 (-2480, 3367) | -1424 (-3725, 832) | 265 (-895, 1422) |  |
| Jul-21 | **3362 (2251, 4462)** | 319 (-1263, 2294) | 1541 (-2598, 5619) | 318 (-1995, 2674) | 1473 (-733, 3704) |  |
| Aug-21 | **3961 (2690, 5226)** | 1317 (-981, 3669) | 3193 (-554, 6925) | **5054 (1771, 8173)** | **2287 (98, 4406)** |  |
| Sep-21 | **6643 (4934, 8333)** | 1988 (-790, 5977) | 4792 (-950, 10498) | **3471 (266, 6585)** | 3005 (-328, 6538) |  |
| Oct-21 | **7252 (5444, 9073)** | 2383 (-1734, 6579) | **6744 (570, 12471)** | **9477 (5920, 12953)** | **4721 (1015, 8252)** |  |
| Nov-21 | **6431 (4650, 8200)** | 482 (-3639, 4706) | 2646 (-4420, 9250) | **9524 (6049, 12886)** | 2094 (-2169, 6126) |  |
| Dec-21 | **-2011 (-3077, -934)** | -1118 (-5496, 4998) | -2127 (-12287, 8260) | **20657 (15356, 26008)** | -795 (-4810, 3133) |  |
| Jan-22 | **-6106 (-7861, -4343)** | -1911 (-9301, 5150) | 551 (-10344, 11889) | **25594 (17916, 33067)** | **-5053 (-10266, -71)** |  |
| Feb-22 | **-4077 (-6406, -1728)** | 615 (-9983, 6248) | -6074 (-18350, 4980) | -2967 (-7865, 1803) | -705 (-8291, 6627) |  |

Table S5 Posterior estimates of model parameters (the main model)

| Parameters | Month | Median | SD | 95% CrI |
| --- | --- | --- | --- | --- |
| alpha_s  (spatial corr. for pCAR) |  | 0.998 | 0.001 | (0.997, 0.999) |
| $\beta_{0}$ |  | -5.303 | 0.367 | (-6.018, -4.556) |
| $f_{infect}$ |  | 0.850 | 0.094 | (0.637, 0.990) |
| $\beta_{mcc}$ (per 1% increase) |  | 0.013 | 0.007 | (-0.002, 0.028) |
| $\beta_{lpopd}$ |  | 0.007 | 0.021 | (-0.035, 0.049) |
| $\beta_{age65-74}$ (per 1% increase) |  | 0.012 | 0.022 | (-0.033, 0.056) |
| $\beta_{age85+}$ (per 1% increase) |  | 0.010 | 0.003 | (-0.051, 0.070) |
| $\beta_{cardio}$ (per 1% increase) |  | 0.003 | 0.003 | (-0.004, 0.009) |
| $\beta_{SVI1}$ |  | 0.077 | 0.224 | (-0.356, 0.525) |
| $\beta_{SVI2}$ |  | -0.012 | 0.209 | (-0.427, 0.402) |
| $\beta_{SVI3}$ |  | -0.068 | 0.141 | (-0.345, 0.210) |
| $\beta_{SVI4}$ |  | -0.304 | 0.192 | (-0.686, 0.076) |
| $\rho$ |  | 0.987 | 0.005 | (0.977, 0.997) |
| $\sigma_{t}$ | 1 | 0.2080 | 0.0260 | (0.1650, 0.2650) |
|  | 2 | 0.0216 | 0.0077 | (0.0088, 0.0386) |
|  | 3 | 0.0199 | 0.0082 | (0.0043, 0.0367) |
|  | 4 | 0.0337 | 0.0067 | (0.0217, 0.0480) |
|  | 5 | 0.0122 | 0.0052 | (0.0043, 0.0245) |
|  | 6 | 0.0213 | 0.0077 | (0.0079, 0.0379) |
|  | 7 | 0.0527 | 0.0081 | (0.0385, 0.0702) |
|  | 8 | 0.0337 | 0.0070 | (0.0214, 0.0489) |
|  | 9 | 0.0428 | 0.0077 | (0.0293, 0.0595) |
|  | 10 | 0.0435 | 0.0082 | (0.0291, 0.0612) |
|  | 11 | 0.0323 | 0.0068 | (0.0206, 0.0469) |
|  | 12 | 0.0097 | 0.0071 | (0.0004, 0.0263) |
|  | 13 | 0.0310 | 0.0067 | (0.0189, 0.0454) |
|  | 14 | 0.0145 | 0.0048 | (0.0066, 0.0253) |
|  | 15 | 0.0188 | 0.0060 | (0.0083, 0.0319) |
|  | 16 | 0.0204 | 0.0054 | (0.0111, 0.0323) |
|  | 17 | 0.0232 | 0.0051 | (0.0144, 0.0344) |
|  | 18 | 0.0266 | 0.0061 | (0.0159, 0.0398) |
|  | 19 | 0.0325 | 0.0072 | (0.0202, 0.0481) |
|  | 20 | 0.0948 | 0.0123 | (0.0734, 0.1217) |
|  | 21 | 0.0688 | 0.0108 | (0.0499, 0.0925) |
| $\beta_{infect,t}$ | 1 | 0.732 | 1.463 | (-2.118, 3.613) |
|  | 2 | **6.628** | **1.664** | **(3.310, 9.845)** |
|  | 3 | **6.578** | **1.835** | **(3.023, 10.229)** |
|  | 4 | **5.450** | **1.766** | **(2.017, 8.942)** |
|  | 5 | **2.570** | **0.494** | **(1.687, 3.622)** |
|  | 6 | **2.823** | **0.558** | **(1.729, 3.939)** |
|  | 7 | **2.330** | **0.655** | **(1.026, 3.633)** |
|  | 8 | **2.163** | **0.678** | **(0.795, 3.468)** |
|  | 9 | -0.202 | 0.658 | (-1.517, 1.076) |
|  | 10 | 2.178 | 1.487 | (-0.678, 5.161) |
|  | 11 | 1.101 | 1.872 | (-2.512, 4.772) |
|  | 12 | **3.086** | **1.337** | **(0.464, 5.725)** |
|  | 13 | 1.147 | 0.972 | (-0.746, 3.047) |
|  | 14 | 2.602 | 1.604 | (-0.509, 5.802) |
|  | 15 | 1.322 | 0.763 | (-0.143, 2.849) |
|  | 16 | **2.516** | **0.976** | **(0.622, 4.466)** |
|  | 17 | **2.827** | **1.163** | **(0.524, 5.064)** |
|  | 18 | 1.175 | 0.975 | (-0.741, 3.048) |
|  | 19 | -0.341 | 0.495 | (-1.341, 0.618) |
|  | 20 | **-0.902** | **0.442** | **(-1.764, -0.011)** |
|  | 21 | -1.001 | 1.957 | (-5.108, 2.645) |

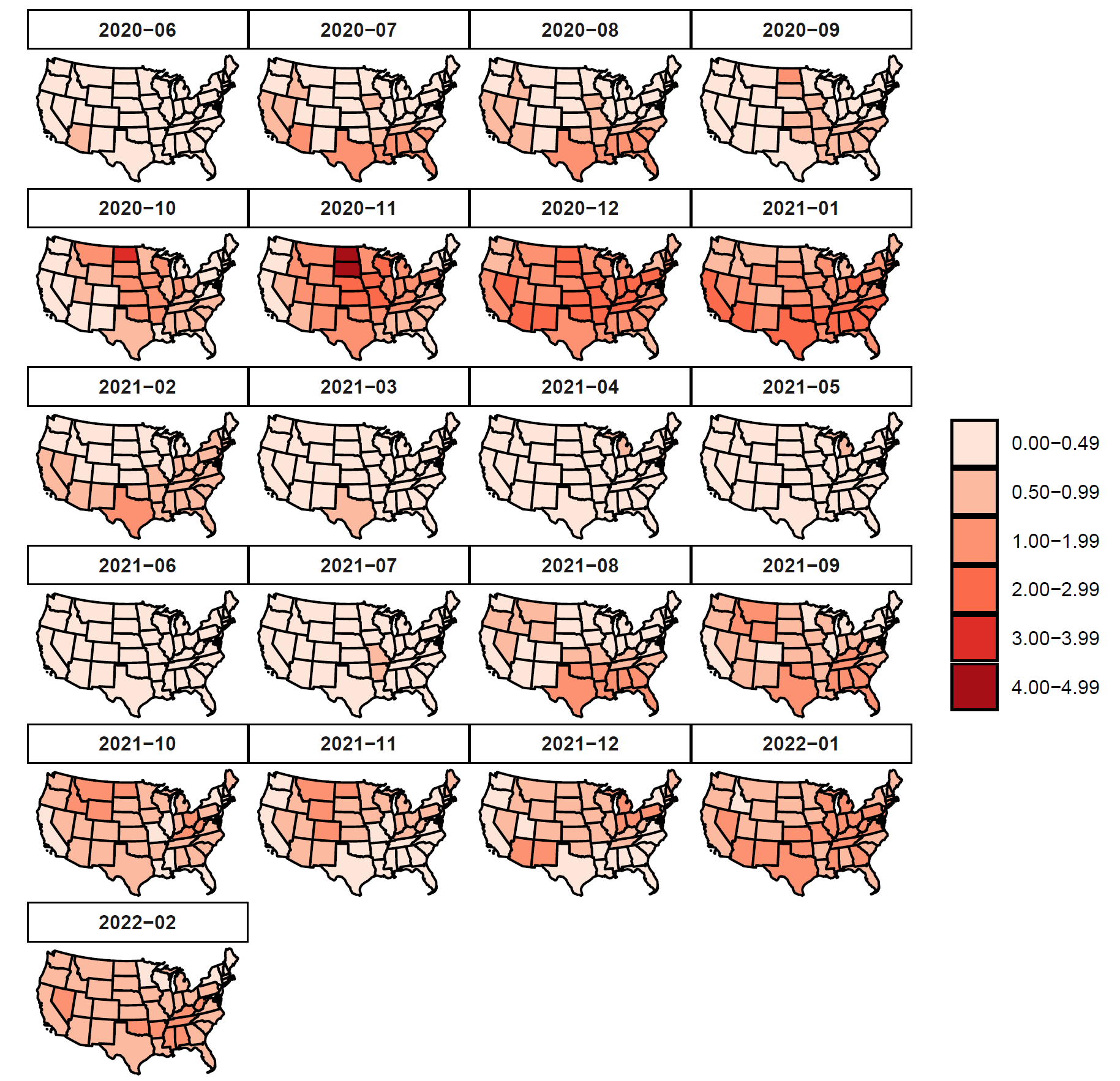

Figure S1 Monthly state-level maps of estimated median total COVID-19 death rate (reported + excess) per 1,000 population (the main model)

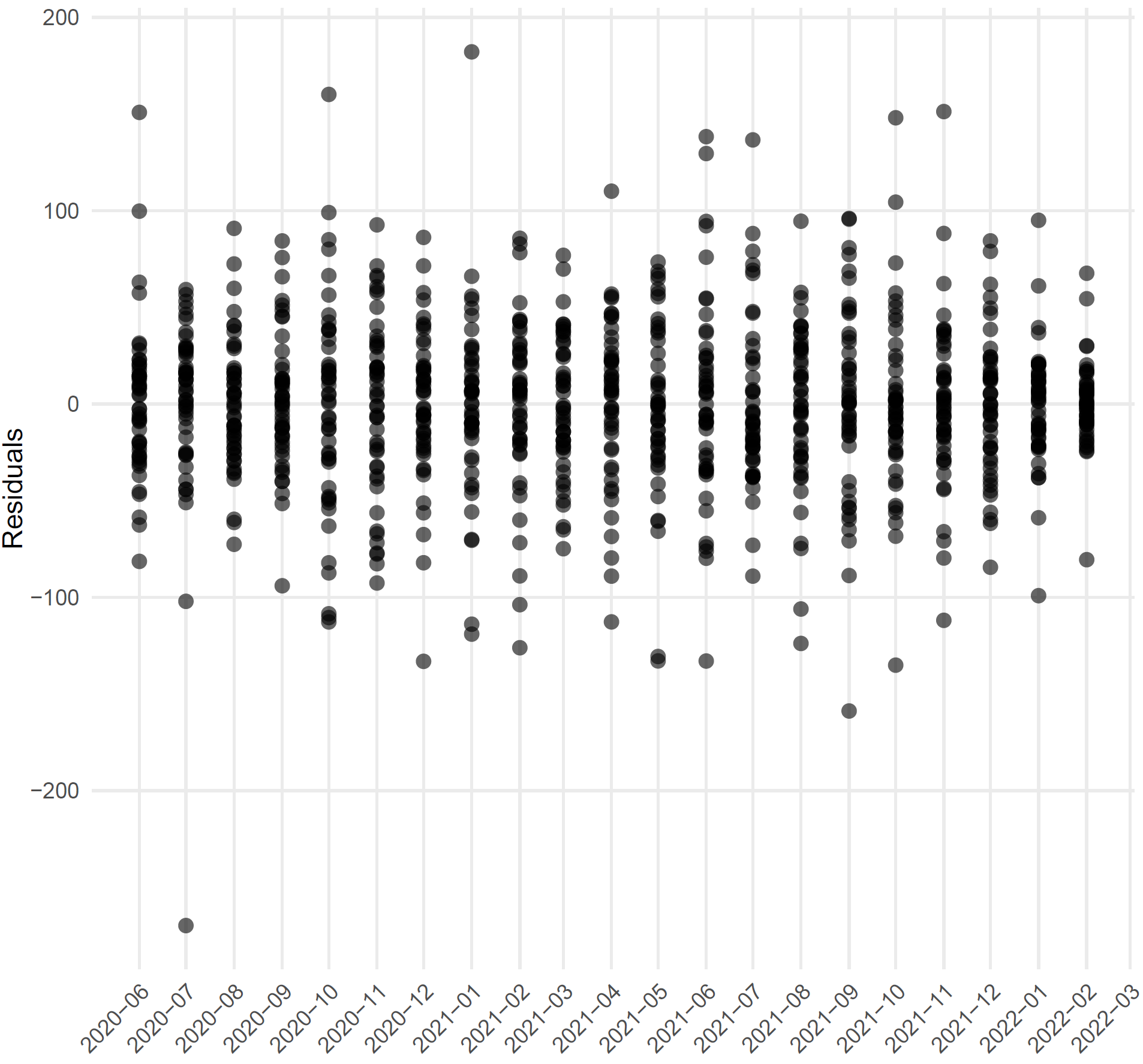

Figure S2 Residuals (fitted – observed) of natural deaths by month (the main model)

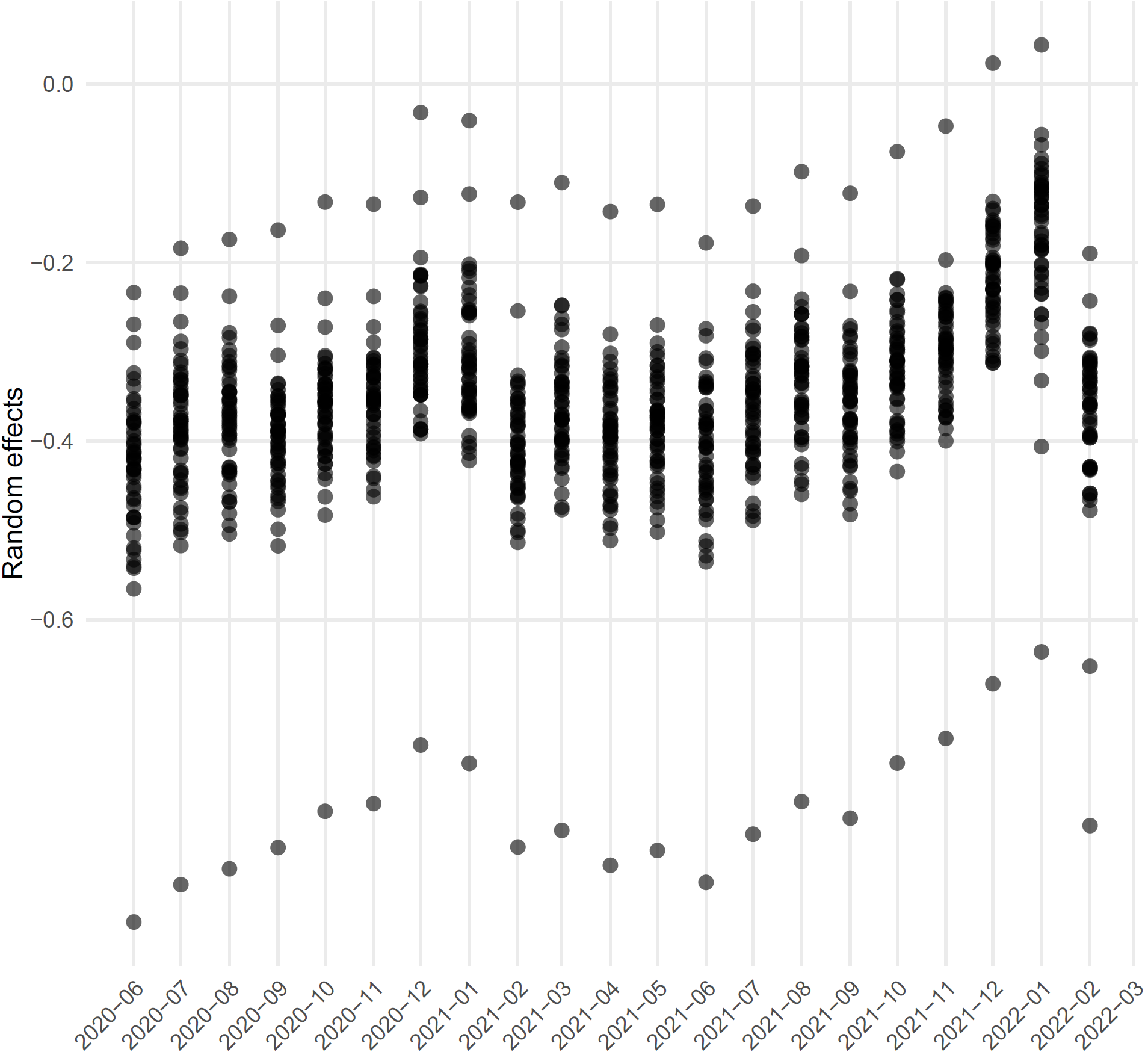

Figure S3 Random effects $\varepsilon_{it}$ of the fitted model by month (the main model)
